# Olfactory task-related brain responses in 532 patients with olfactory dysfunction

**DOI:** 10.64898/2026.12.22.26371259

**Authors:** Yanyang Huang, Sanne Boesveldt, Wilbert Boek, Paul Smeets

## Abstract

Olfactory dysfunction affects approximately one in five individuals and can have substantial health consequences. Although olfactory functional MRI has been widely used to investigate its neural correlates, small and clinically homogeneous samples have limited understanding of how odor-induced brain responses relate to olfactory ability and clinical characteristics. This study aimed to characterize the brain responses to expected odor stimulation in patients with olfactory dysfunction, and to determine how these responses relate to their olfactory ability and clinical characteristics, including etiology, duration and olfactory dysfunction severity.

We conducted a cross-sectional analysis on a large clinical functional MRI dataset containing 532 patients with olfactory dysfunction and 85 individuals with normal olfaction. During scanning, participants were cued for possible odor exposure, followed unpredictably by odor or odorless air, and repeatedly rated perceived odor intensity.

Both the patient and control group showed greater activation in olfactory regions including the amygdala, hippocampus and orbitofrontal cortex during odor exposure than during odorless air exposure, consistent with higher intensity ratings for odor. Compared with the control group, the patient group showed reduced activation in the amygdala during odor exposure compared to both odorless air exposure and visual fixation, whereas reductions during odorless air exposure compared to fixation were more widespread, particularly in orbitofrontal and insular regions. Activation in primary olfactory regions during odor exposure compared with visual fixation was positively associated with olfactory ability and perceived odor intensity. In contrast, activation in higher-order olfactory-associated regions of the odor versus odorless air contrast was negatively associated with perceived odor intensity differences between odor and odorless air trials. Longer disease duration was associated with reduced odor versus odorless air responses in the amygdala and orbitofrontal cortex, whereas etiology-related differences were limited. Exploratory whole-brain analyses additionally identified greater anterior cingulate activation in patients with congenital olfactory dysfunction than in those with other etiologies.

These findings suggest that olfactory dysfunction involves reduced engagement of higher-order olfactory regions during active olfactory processing even in the absence of odor stimulation, and that the magnitude of brain responses in primary olfactory regions is associated with olfactory ability and duration of disease. These findings provide a benchmark for future neuroimaging studies of olfactory dysfunction and a foundation for evaluating the potential of functional neuroimaging to complement clinical assessment of olfactory function.

## Introduction

Olfactory dysfunction is a prevalent sensory impairment with substantial clinical consequences, affecting approximately one in five individuals in the general population.^1^ It encompasses both quantitative reductions in olfactory function, such as hyposmia and anosmia, and qualitative disturbances such as parosmia and phantosmia. The present work focuses on quantitative olfactory dysfunction. Its clinical relevance extends beyond the impairment of smell itself: olfactory dysfunction is a well-established early feature of Parkinson’s disease and is also frequently observed in the early stages of Alzheimer’s disease and other neurodegenerative disorders.^2–4^ In addition, olfactory dysfunction has been associated with a wide range of other medical conditions^5^ and has emerged as a prospective marker of increased mortality risk.^6,7^ Olfactory dysfunction can also substantially affect food enjoyment, detection of environmental hazards, emotional well-being, social functioning, and overall quality of life.^8–10^ Given this broad clinical burden, it is important to characterize the neural alterations associated with olfactory dysfunction.

To characterize the neural correlates of olfactory dysfunction, previous studies have used task-based functional magnetic resonance imaging (fMRI) to examine brain responses during odor stimulation. Such studies have generally reported weaker or absent odor-evoked responses in patients than in normosmic individuals, particularly in primary olfactory regions, including the piriform cortex, entorhinal cortex, and amygdala, as well as olfactory-associated regions such as the orbitofrontal cortex and anterior insula.^11–16^ However, these findings are not entirely consistent. For example, some studies detected no significant differences in odor-evoked activation between patients and normosmic individuals,^17,18^ while others reported greater activation in patients, also in regions extending beyond the core olfactory network.^13,19^ Such discrepancies may partly reflect the generally small sample sizes, methodological and clinical heterogeneity.^20–23^

Among these sources of variability, clinical heterogeneity is especially important to consider. Etiology may be particularly relevant because congenital, post-infectious, post-traumatic, sinonasal, and neurodegenerative olfactory disorders arise from different peripheral and central pathophysiology.^24,25^ Several studies have directly compared task-evoked fMRI activation between different clinical groups. For example, Georgiopoulos *et al.*^26^ and Tremblay *et al.*^27^ compared Parkinson’s disease with non-Parkinson’s groups with olfactory dysfunction and reported distinct patterns of odor-related activation for these groups. In contrast, Yildirim *et al.*^28^ found no significant differences in odor-induced brain activation between COVID-19-related and non-COVID-19 post-viral olfactory dysfunction. Beyond etiology, patients may also differ in other clinical characteristics that have been associated with brain responses, including the severity^15,16,18,26,29^ and duration^12^ of olfactory dysfunction. However, these clinical characteristics have rarely been examined together in sufficiently large samples. This may help clarify discrepancies in previous neuroimaging findings by determining in how far neural alterations differ according to the etiology, severity, or duration of olfactory dysfunction.

A further challenge in interpreting olfactory fMRI findings arises from the choice of the reference condition (‘baseline’). Most task-fMRI studies have characterized odor-related responses compared to passive reference condition, such as ‘rest’ (visual fixation on a cross-hair) or rest + odorless air, often using predictable ON/OFF block designs, in which participants can anticipate when odor stimulation will occur.^12–15,17–19,26–28^ However, this approach does not isolate brain responses specifically attributable to odor input, because it may also capture sniffing, expectation, sensory attention, and general task engagement. Previous studies have demonstrated that sniffing in the absence of odorants can activate olfaction-related brain regions, indicating that neural responses in these regions are not exclusively driven by odor stimulation.^29–31^ Interpretation of patient–control differences is further complicated by evidence that individuals with olfactory dysfunction may show altered sniffing behavior.^32^ Moreover, attention to olfaction can modulate activity in primary olfactory cortex^33^ and functional connectivity within olfactory network.^34^ Thus, comparisons with passive reference conditions may conflate brain responses to odor stimulation with differences in sniffing and broader task-context-related processes. Randomized, task-matched odorless air exposure can better isolate brain responses associated with odor processing. Although such reference conditions have been used in healthy participants and other populations,^33–37^ their application in populations with primary olfactory dysfunction remains limited. Reichert, Postma, Smeets, Boek, de Graaf, Schöpf and Boesveldt ^29^ using a subset of the present dataset, reported significant piriform cortex responses to odor stimulation compared to odorless air trials in patients with olfactory dysfunction. However, because that study did not include a normosmic control group, it remains unclear whether this odor-specific brain response was altered compared to normal olfactory function.

The present study used a large task-based fMRI dataset of patients with olfactory dysfunction and normosmic individuals to characterize brain responses to odor and blank (odorless air) stimulation, before which participants were cued to anticipate odor stimulation. By combining a large and clinically diverse sample with comparisons of cued odor and odorless trials against a low-level baseline (visual fixation) and directly against each other, this study aimed to provide a more comprehensive characterization of olfactory task-related brain responses in olfactory dysfunction and to determine how these responses vary with clinical characteristics.

## Method

### Study design and participants

This study used a cross-sectional clinical dataset acquired with an olfactory fMRI protocol based on the paradigm previously described by Reichert *et al*^29^ Patients visited the Smell and Taste Centre at Hospital Gelderse Vallei (Ede, the Netherlands), between July 2015 and December 2024 after referral for quantitative assessment of olfactory function. For the present analyses, 617 participants were retained only if they had complete behavioral olfactory assessment, structural MRI, and task-based fMRI data after quality control. (**Figure 1**). The final sample included 532 patients with olfactory dysfunction and 85 normosmic individuals. The patient group comprised 257 individuals with hyposmia and 262 individuals with anosmia, and 13 individuals with clinically diagnosed olfactory dysfunction who had incomplete psychophysical data and could therefore not be further classified. The normosmic control group consisted of 28 clinical participants from the patient database with normal psychophysical olfactory performance and 57 healthy normosmic participants recruited separately. The participant characteristics are shown in Table 1. In accordance with the Declaration of Helsinki, all patients gave permission for the use of their medical records for this study, and healthy individuals provided informed consent.

**Figure 1.**
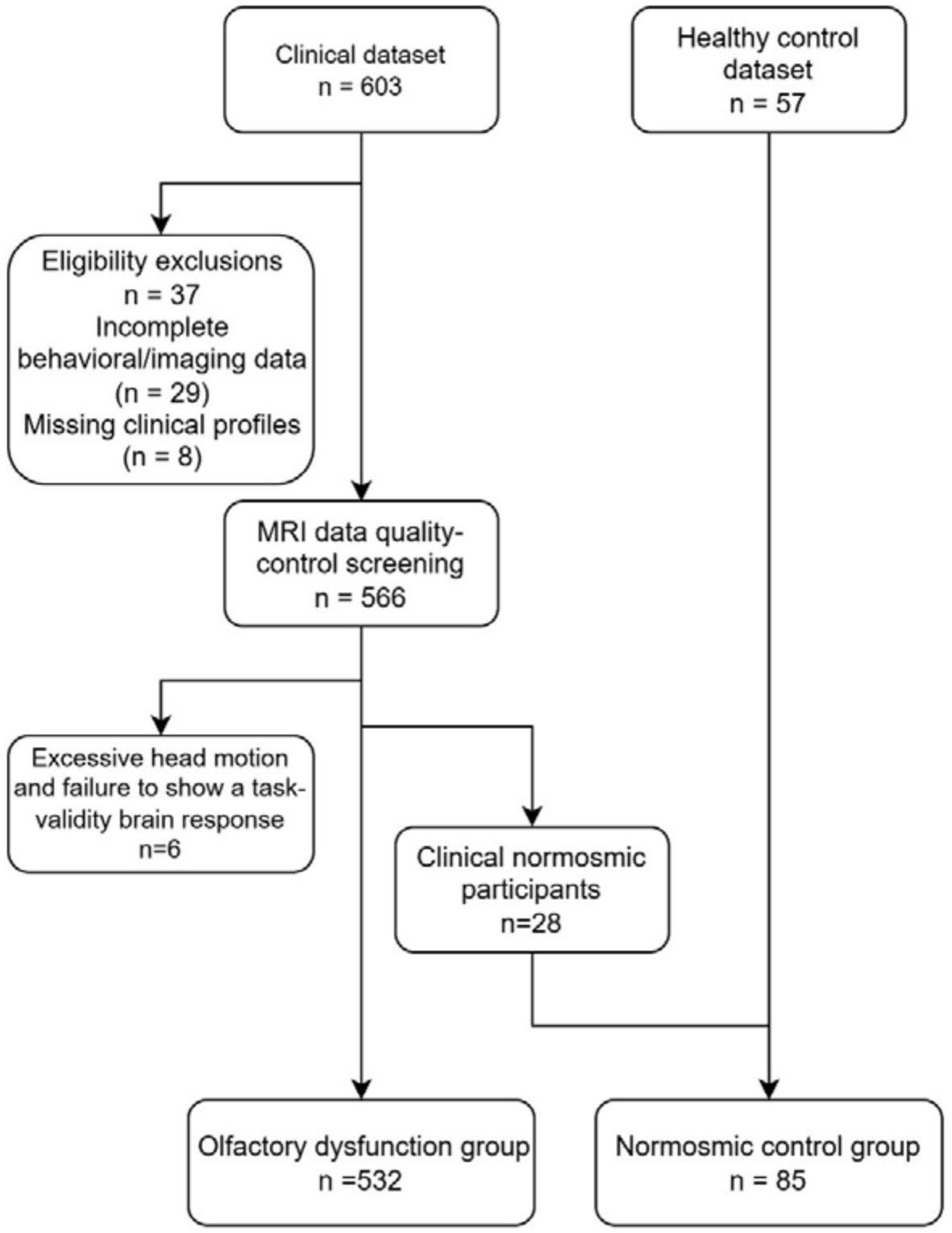
Flowchart of the data inclusion.

**Table 1.** Participant characteristics.

| **Characteristic** | **OD group (*n* = 532)** | **NC group (*n* = 85)** | **\*Group difference, *P*** |
|---|---|---|---|
| Age, years, mean (SD) | 56.2 (15.8) | 47.2 (15.9) | <0.001 |
| Sex, female /male | 301 / 231 | 47 / 38 | 0.82 |
| Odor identification score, mean (SD)** | 6.1 (2.9) | 12.0 (1.8) | <0.001 |
| ***Disease duration, years, median [IQR] | 3.5 [1.9, 10.0] | Not applicable | Not applicable |
| Etiology | Postinfectious: 160/ sinonasal: 109/ idiopathic: 113/ post-traumatic: 80/ congenital: 30/ other: 40 | Not applicable | Not applicable |

Data stratified by etiology subgroup are provided in Supplementary Table S1. *n*, sample size; SD, standard deviation; IQR, interquartile range; NC, normosmic control; OD, olfactory dysfunction.
\* Welch *t*-tests were used for continuous variables; *chi-square* tests were used for categorical variables.
\*\* Odor identification was assessed using the 16-item Sniffin’ Sticks identification test. For participants assessed with the UPSIT, scores were converted to Sniffin’ Sticks 16-item identification-equivalent scores using the method described by Lawton et al <sup>40</sup>, and the original and converted scores were combined.
\*\*\* The duration of olfactory dysfunction was reported by 482 of 532 patients (90.6%).

### Procedure

Patients underwent a standardized clinical assessment comprising psychophysical testing of orthonasal olfactory function, gustatory and retronasal olfactory function, nasal endoscopy, and review of medical history. In addition, CT and MRI scans were obtained and evaluated by a radiologist, including assessment of the sinonasal anatomy, olfactory bulbs and tracts, and other structural abnormalities that could contribute to olfactory dysfunction. These clinical findings were used to characterize the olfactory impairment and determine its probable etiology and duration. Healthy participants only underwent psychophysical testing of orthonasal olfactory function. All participants underwent structural MRI and task-based functional MRI. Only orthonasal olfactory test scores and the task-fMRI data were included in the analyses reported here.

### Assessment of olfactory function

Olfactory function was assessed using either the Sniffin’ Sticks test battery or, during the COVID-19 period, the University of Pennsylvania Smell Identification Test (UPSIT). The Sniffin’ Sticks battery comprised odor threshold (T), discrimination (D), and identification (I) subtests, which were summed to obtain the TDI composite score. Participants tested with Sniffin’ Sticks were classified as anosmic, hyposmic, or normosmic according to established TDI cutoffs.^38^ Participants tested with UPSIT were classified as anosmic, hyposmic, or normosmic using established normative criteria.^39^ For analyses requiring a continuous odor identification measure across both test types, UPSIT scores were converted to Sniffin’ Sticks 16-item identification-equivalent scores using the previous conversion method.^40^ The original Sniffin’ Sticks identification scores and converted UPSIT scores were then combined into a single odor identification measure for analysis.

### MRI data acquisition

Structural MRI scans were acquired on a 3 T Siemens Magnetom Verio or a 3 T Philips Ingenia Elition X scanner with the use of a 32-channel head coil. For participants scanned before December 2023, a 2D T_1_ weighted sequence was used (TR/TE = 1900/2.26 ms; flip angle = 9°; 192 sagittal slices, resolution 1 x 1 x 1 mm). For participants scanned from January 2024 onward, a 3D T_1_-weighted fast field echo sequence was used (TR/TE = 980/4.5 ms; flip angle = 8°; 450 sagittal slices, resolution 0.8 x 0.8 x 0.8 mm). Participants underwent functional MRI during odor stimulation. Before December 2023, a 2D gradient-echo Echo-Planar Imaging (EPI) scan was acquired (TR/TE = 2240/25 ms; flip angle = 90°; GRAPPA factor = 2; 45 axial slices; resolution 3 × 3 × 3 mm; 847 dynamics). From January 2024 onward, a single-shot multi-band gradient-echo EPI scan was acquired (TR/TE = 950/25 ms; flip angle = 57°; multiband factor = 3, SENSE factor = 2.2 (AP); 60 axial slices; resolution 2.2 × 2.2 × 2.2 mm; 940 dynamics).

Olfactory stimuli were delivered birhinally through an MRI-compatible, computer-controlled olfactometer (Burghart, Wedel, Germany). The fMRI paradigm has been described in detail by Reichert *et al.* ^29^ and is summarized briefly here (Figure 2). Odor pulses were embedded in a continuous stream of odorless humidified air. Blank sniffing trials followed the same task timing but did not include odor delivery. Food-related odorants were used as familiar and ecologically relevant stimuli, including chocolate and beef odors. Each odor pulse lasted 2000 ms, and inter-stimulus intervals were jittered between 11 and 20 s. For scans acquired before December 2023, the task was administered as a single functional run comprising two blocks separated by a one-minute rest period. From January 2024 onward, the same task design, stimuli, and trial structure were retained, but the two blocks were acquired as two separate functional runs. Each participant was presented with 20 chocolate odor trials, 20 beef odor trials, 20 odorless blank sniffing trials and 20 odor-picture trials (10 chocolate and 10 beef). Each trial began with a 1-s cue consisting of a fixation cross that changed color from white to red. Participants were instructed to sniff inhale through the nose every time they saw the fixation cross turn red. Trial order was pseudorandomized within blocks. To maintain participants’ attention, a subset of 30 odor and blank trials was followed by the question “How intense did you perceive the odor?”, with response anchors ranging from “not strong at all” to “very strong.” Additionally, 11 odor-picture trials were followed by the question “How well did the picture and the odor match?”, with anchors ranging from “not matching at all” to “very matching.” Participants responded using a visual analogue scale (VAS; 0–100) by moving a cursor with their right thumb via a button box.

**Figure 2.**
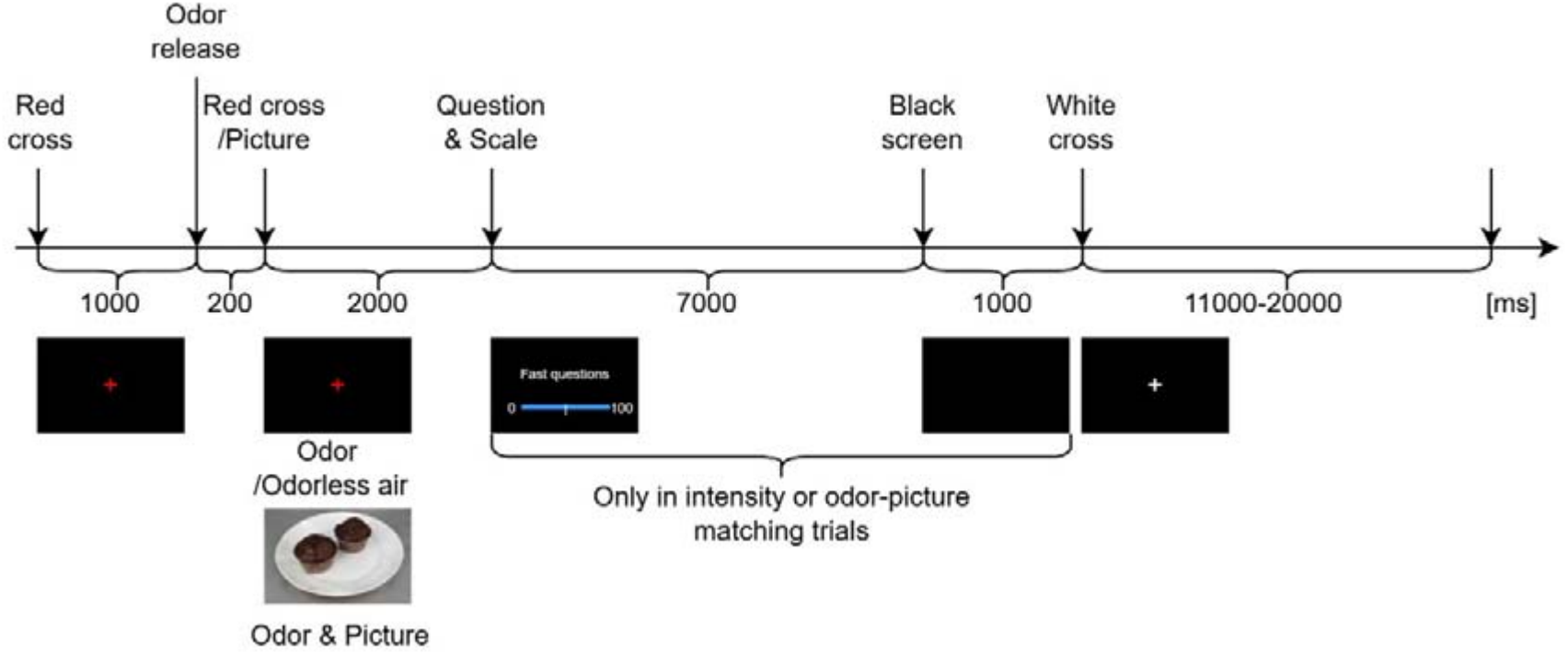
Overview of the olfactory fMRI task.

### fMRI Data preprocessing

MRI data were preprocessed in SPM12 in MATLAB2021a. Slice-timing correction was applied to conventional EPI data but omitted for multiband EPI data because of its short repetition time (TR = 950 ms). Subsequent preprocessing included motion correction through rigid-body realignment, co-registration of functional and structural images, spatial normalization to Montreal Neurological Institute (MNI) space, and smoothing with a 6-mm full-width at half-maximum Gaussian kernel. Motion artifacts were identified and repaired using the ArtRepair toolbox.^41^ Data were excluded if more than 20% of functional volumes were repaired and if the odor-picture condition versus rest showed fewer than 20 activated voxels within a predefined visual cortex mask comprising the bilateral superior, middle, and inferior occipital gyri, as defined by the Automated Anatomical Labelling Atlas 3 (AAL3), at an uncorrected voxel-level threshold of *P* < 0.001.

### fMRI data analysis

At the subject level, task-related responses were modeled using a general linear model. Separate regressors were specified for chocolate odor, beef odor, odorless blank sniffing, chocolate odor with chocolate muffin picture, beef odor with steak picture, and rating events. Six realignment parameters were included as nuisance regressors.

Group-level analyses were conducted using both region-of-interest (ROI) and whole-brain approaches. For the ROI analyses, a total of 28 a priori anatomical masks were defined using the AAL3 atlas, based on olfactory and olfactory-associated regions identified in previous research.^29^ These masks covered bilateral olfactory cortex, amygdala, orbitofrontal cortex (superior, medial, and inferior regions), gyrus rectus, insula, anterior cingulate cortex, hippocampus, parahippocampal gyrus, caudate, putamen, and superior and middle temporal poles. Within each a priori anatomical mask, functional ROIs (fROIs) were defined as 6-mm spheres centered on the peak voxel of the all-odor (including odor and odor-picture trials) > rest contrast in the normosmic group. For each participant, mean contrast estimates were extracted from their contrast images for odor > rest, blank > rest, and odor > blank within each fROI using MarsBaR.^42^ Subsequently, statistical analyses on these data were performed using custom Python scripts (version 3.12.0), with pandas (3.0.2) for data management, NumPy (2.4.4) for numerical computations, statsmodels (0.14.6) and Patsy (1.0.2) for regression modeling, and SciPy (1.17.1) for statistical inference. fROI analyses were conducted using separate multiple linear regression models adjusted for age, sex, and scanner/protocol, with heteroscedasticity-consistent standard errors. Predictors of interest were group, olfactory function, perceptual intensity, etiology, or duration of olfactory dysfunction, depending on the analysis. To align perceptual and fMRI comparisons, odor > blank fROI estimates were related to odor-minus-blank intensity differences, whereas odor > rest estimates were related to mean odor-intensity ratings. Etiology was entered as a categorical predictor in patients, with pairwise comparisons performed only if there was a significant omnibus effect. Duration analyses included only patients with acquired olfactory dysfunction and clear duration, excluding congenital cases and those with uncertain duration. For each predefined contrast and predictor family, false-discovery-rate (FDR) correction was applied across the 28 fROIs, with (*q <* 0.05) considered significant.

To determine whether effects extended beyond the a priori olfactory fROIs, exploratory voxel-wise whole-brain analyses were conducted in SPM12 for the odor > rest, blank > rest, and odor > blank contrasts. Subject’s contrast images were entered into separate group-level models. Within-group activation patterns were assessed using one-sample t-tests. Group differences were examined using two-sample t-tests, with age, sex, and scanner as covariates of no interest. Whole-brain associations with olfactory function, in-scanner intensity ratings, and duration of olfactory dysfunction were examined using separate one-sample t-tests with a covariate of interest and age, sex, and scanner as nuisance covariates. Duration analyses were restricted to patients with acquired olfactory dysfunction and clear duration. Etiology-related differences were evaluated within the patient group using a one-way analysis of covariance (ANCOVA), with age, sex, and scanner as nuisance covariates, followed by post hoc contrasts when there was a significant omnibus effect of etiology. Whole-brain statistical significance was defined as a cluster-level family-wise error–corrected *P* value below 0.05 (*P*_FWE_ < 0.05).

### Perceptual intensity analysis

Perceptual intensity were averaged within each participant and condition before group-level analysis. Approximately normally distributed variables are summarized as mean ± standard deviation, whereas markedly skewed or zero-inflated variables are summarized as median and interquartile range. Within-group differences in perceived intensity ratings between odor and blank trials were assessed using paired-samples t-tests, conducted separately for the patient and normosmic control groups. Between-group differences in odor-minus-blank intensity difference scores, odor intensity, and blank intensity were assessed using linear regression models, with group as the predictor of interest and age and sex as covariates. Unless otherwise specified, statistical significance was defined as *P* < 0.05.

## Results

### Perceptual intensity during the fMRI task

Perceptual intensity indicated that both patients with olfactory dysfunction and normosmic individuals distinguished odor stimulation from odorless air during the fMRI task. Both groups rated intensity in odor trials as greater than that in blank trials (normosmic individuals: odor, 71.4 ± 20.1; blank, 10.6 [3.7, 22.9]; patients: odor, 41.4 ± 21.2; blank, 3.8 [0.0, 16.8]; paired *t*-tests, both *P* < 0.001). After adjustment for age and sex, patients showed a smaller odor-minus-blank intensity difference than normosmic individuals (β for patients compared to normosmic individuals = −23.1, SE *=* 2.6, *P* < 0.001), reflecting both lower odor intensity (β = −28.2, SE = 2.5, *P* < 0.001) and lower blank intensity (β = −5.1, SE *=* 1.7, *P* = 0.003). (**Figure 3**).Clinical and perceptual characteristics stratified by etiology subgroup are provided in **Supplementary Table S1**.

**Figure 3.**
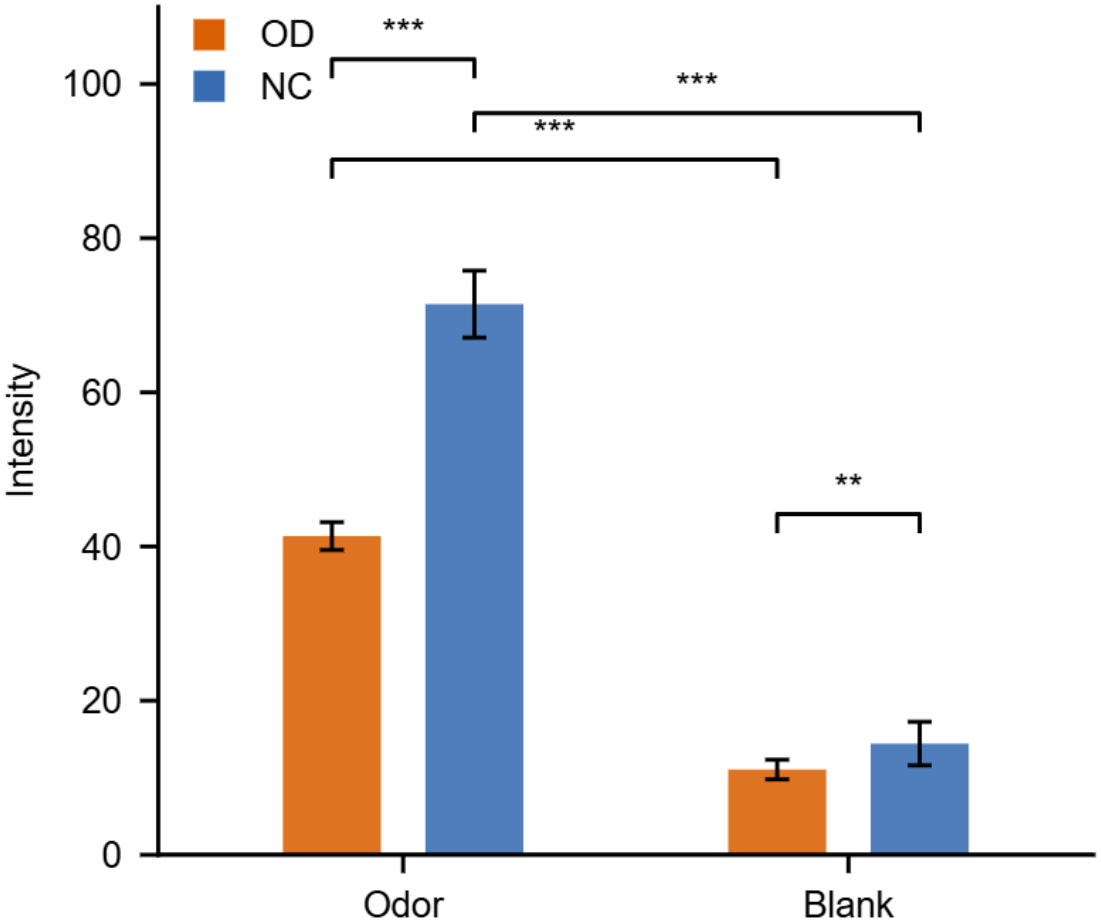
Intensity ratings during the fMRI task. Odor and blank trial intensity ratings are shown for olfactory dysfunction (OD, orange) group, normosmic control (NC, blue). Within-group comparisons tested odor versus blank ratings. Between-group differences in odor intensity and blank intensity difference scores were estimated using linear regression models adjusted for age and sex. Error bars indicate standard errors. **: *P < 0.01*, ***, *P < 0.001*.

### Activation in fROIs

Compared with the normosmic control group, the patient group showed reduced activation in the right amygdala and left gyrus rectus during odor exposure compared to rest. During blank exposure compared to rest, reduced activation was observed in the bilateral insula, right orbitofrontal cortex, left gyrus rectus, right caudate and putamen, and bilateral superior temporal poles. For odor exposure compared to blank exposure, the patient group showed reduced activation in the left amygdala and right middle and superior temporal poles. No fROI showed significantly stronger responses in patients than in normosmic participants for any contrast. FDR-corrected results are shown in **Figure 4**; uncorrected results are presented in **Supplementary Figure S1**.

**Figure 4.**
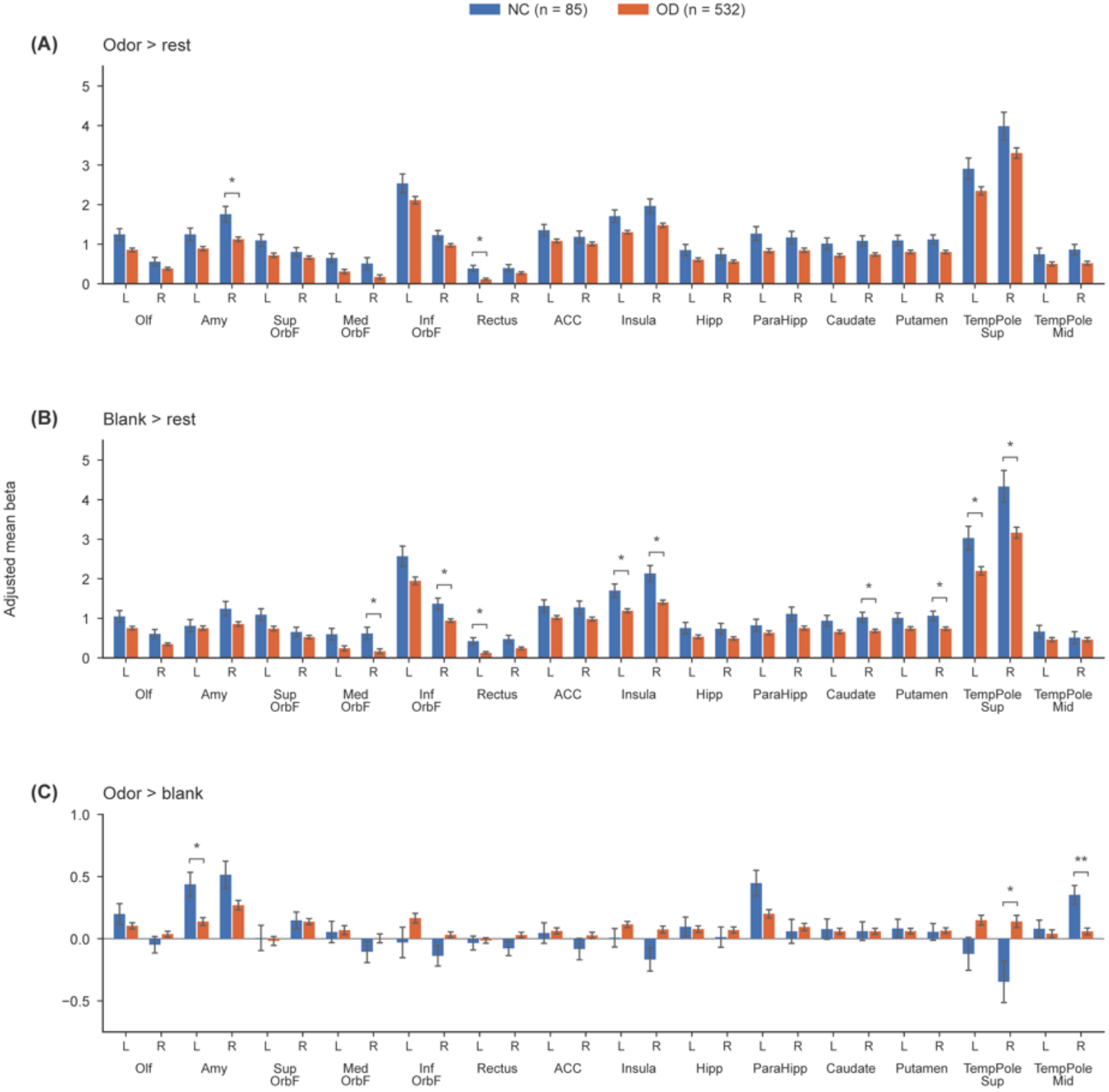
fROI-based group differences in task-related responses. Estimated marginal mean contrast values are shown for olfactory dysfunction (OD, orange) group, normosmic control (NC, blue) across 28 predefined olfactory fROIs for **(A)** odor > rest, **(B)** blank > rest, and **(C)** odor > blank. Error bars indicate standard errors of the adjusted marginal means. Group comparisons are adjusted for age, sex, and scanner/protocol. Asterisks indicate statistical significance after FDR correction across the 28 fROIs within each contrast: \**q* < 0.05, \*\**q* < 0.01, and \*\*\**q* < 0.001. Abbreviations: Olf, olfactory cortex; Amy, amygdala; Sup OrbF, superior orbitofrontal cortex; Med OrbF, medial orbitofrontal cortex; Inf OrbF, inferior orbitofrontal cortex; Rectus, gyrus rectus; ACC, anterior cingulate cortex; Insula, insula; Hipp, hippocampus; ParaHipp, parahippocampal gyrus; TempPole Sup, superior temporal pole; TempPole Mid, middle temporal pole; L, left; R, right; NC, normosmic control group; OD, olfactory dysfunction group.

### Associations between fROI activation, perceptual intensity and clinical characteristics

Perceptual intensity, olfactory identification, and OD duration were associated with brain responses to odors, but no significant omnibus effect of etiology was observed for either contrast. Selected associations are shown in **Figure 5**, and the complete fROI-wise association pattern is summarized in **Supplementary Figure S2**.

**Figure 5.**
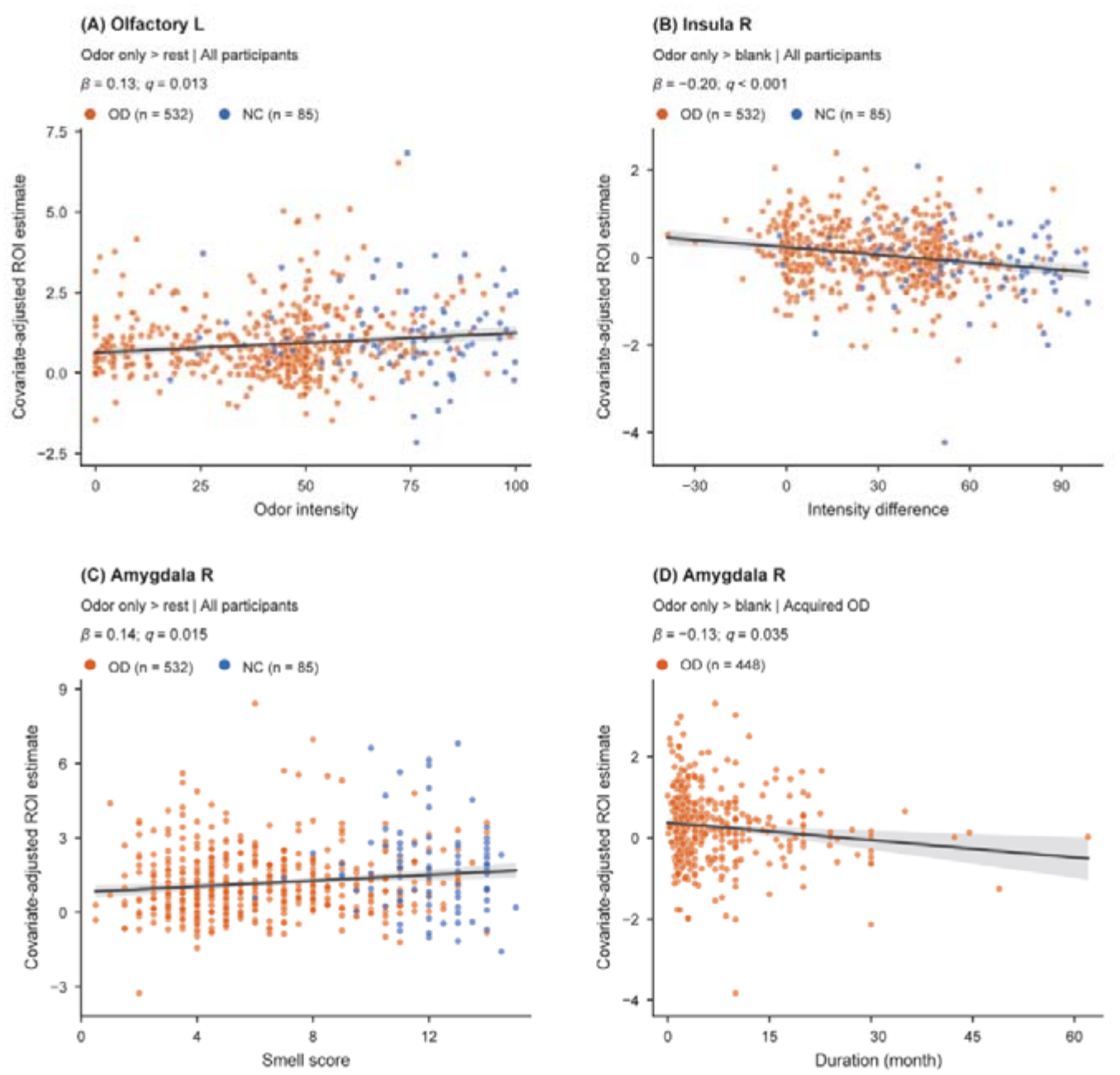
Selected associations between fROI activation and perceived odor intensity, olfactory function and duration of olfactory dysfunction. Selected associations between estimated marginal mean contrast values and perceived odor intensity, olfactory function, and duration of olfactory dysfunction are shown for with olfactory dysfunction (OD, orange) group, normosmic control (NC, blue). Lines and shaded bands show covariate-adjusted regression estimates and 95% confidence intervals. Models were adjusted for age, sex, and scanner/protocol, with FDR correction across 28 fROIs within each contrast–predictor family (*q* < 0.05). (A) Odor intensity and left olfactory cortex response for odor > rest. (B) Odor-minus-blank intensity difference and right insula response for odor > blank.(C) Olfactory identification score and right amygdala response for odor > blank. (D) Duration of olfactory dysfunction and right amygdala response for odor > blank in the OD group.

Across the full sample, higher perceived odor intensity was associated with greater odor-related responses compared to rest in the left olfactory cortex (β = 0.13, 95% CI [0.05, 0.21], *q* = 0.013), and left parahippocampal gyrus (β = 0.14, 95% CI [0.06, 0.21], *q* = 0.005). Olfactory identification ability was also positively associated with odor responses in the left olfactory cortex (β = 0.13, 95% CI [0.05, 0.22], *q* = 0.026), left parahippocampal gyrus (β = 0.14, 95% CI [0.06, 0.23], *q* = 0.015), and right amygdala (β = 0.14, 95% CI [0.06, 0.22], *q* = 0.015). For the odor > blank contrast, no positive association with the perceived odor-minus-blank intensity difference survived FDR correction. Instead, A larger perceived odor-minus-blank intensity difference was associated with a smaller odor > blank BOLD response in the right insula (β = −0.20, 95% CI [−0.29, −0.12], *q* < 0.001), right inferior orbitofrontal cortex (β = −0.18, 95% CI [−0.26, −0.09], *q* < 0.001), right superior temporal pole (β = −0.14, 95% CI [−0.22, −0.06], *q* = 0.009), right anterior cingulate cortex (β = −0.14, 95% CI [−0.21, −0.06], *q* = 0.006), left inferior orbitofrontal cortex (β = −0.13, 95% CI [−0.21, −0.05], *q* = 0.015), left anterior cingulate cortex (β = −0.12, 95% CI [−0.20, −0.04], *q* = 0.019), left superior temporal pole (β = −0.11, 95% CI [−0.20, −0.03], *q* = 0.027), left insula (β = −0.11, 95% CI [−0.19, −0.03], *q* = 0.021), and left putamen (β = −0.11, 95% CI [−0.20, −0.02], *q* = 0.048). Higher identification scores were associated with greater odor > rest BOLD responses in the left parahippocampal gyrus (β = 0.14, 95% CI [0.06, 0.23], *q* = 0.015), right amygdala (β = 0.14, 95% CI [0.06, 0.22], *q* = 0.015), and left piriform cortex (β = 0.13, 95% CI [0.05, 0.22], *q* = 0.026).

Among patients with OD, severity or duration of olfactory dysfunction, perceived odor intensity was not significantly associated with odor-related responses compared to rest after FDR correction. For the odor > blank contrast, however, a larger perceived odor-minus-blank intensity difference was associated with lower contrast estimates in the right insula (β = −0.18, 95% CI [−0.27, −0.09], *q* = 0.002) and right inferior orbitofrontal cortex (β = −0.15, 95% CI [−0.24, −0.06], *q* = 0.021). No association with the severity olfactory dysfunction survived FDR correction. Longer duration of olfactory dysfunction was associated with lower odor > blank BOLD responses in the right superior orbitofrontal cortex (β = −0.14, 95% CI [−0.23, −0.06], *q* = 0.019) and right amygdala (β = −0.13, 95% CI [−0.21, −0.05], *q* = 0.035). No significant omnibus effects of etiology on fROI activation was observed for any contrast. Among the normosmic control group, no significant associations between brain activation and olfactory identification function, or perceived odor intensity were observed after FDR correction across fROIs.

### Exploratory whole-brain analyses

#### Whole-brain responses to odor and blank stimulation

Both groups showed widespread activation for the odor > rest and blank > rest contrasts, encompassing core olfactory and olfactory-associated regions including the piriform cortex, amygdala, orbitofrontal cortex and gyrus rectus, insula, anterior cingulate cortex, parahippocampal gyrus, hippocampus, and striatal regions. For the odor > blank contrast, normosmic group showed significant activation in olfaction-related medial temporal regions, with clusters located in the amygdala and extending into the hippocampal and parahippocampal regions, as well as the olfactory cortex. Additional clusters were identified in the left angular/inferior parietal region and left postcentral gyrus. Patient group showed a similar but more extensive pattern, with additional activation in the calcarine, lingual, and cuneus regions, as well as the precuneus and supplementary motor area, together with broader bilateral insular and orbitofrontal involvement. (**Figure 6 A–C; Table 2**).

**Figure 6.**
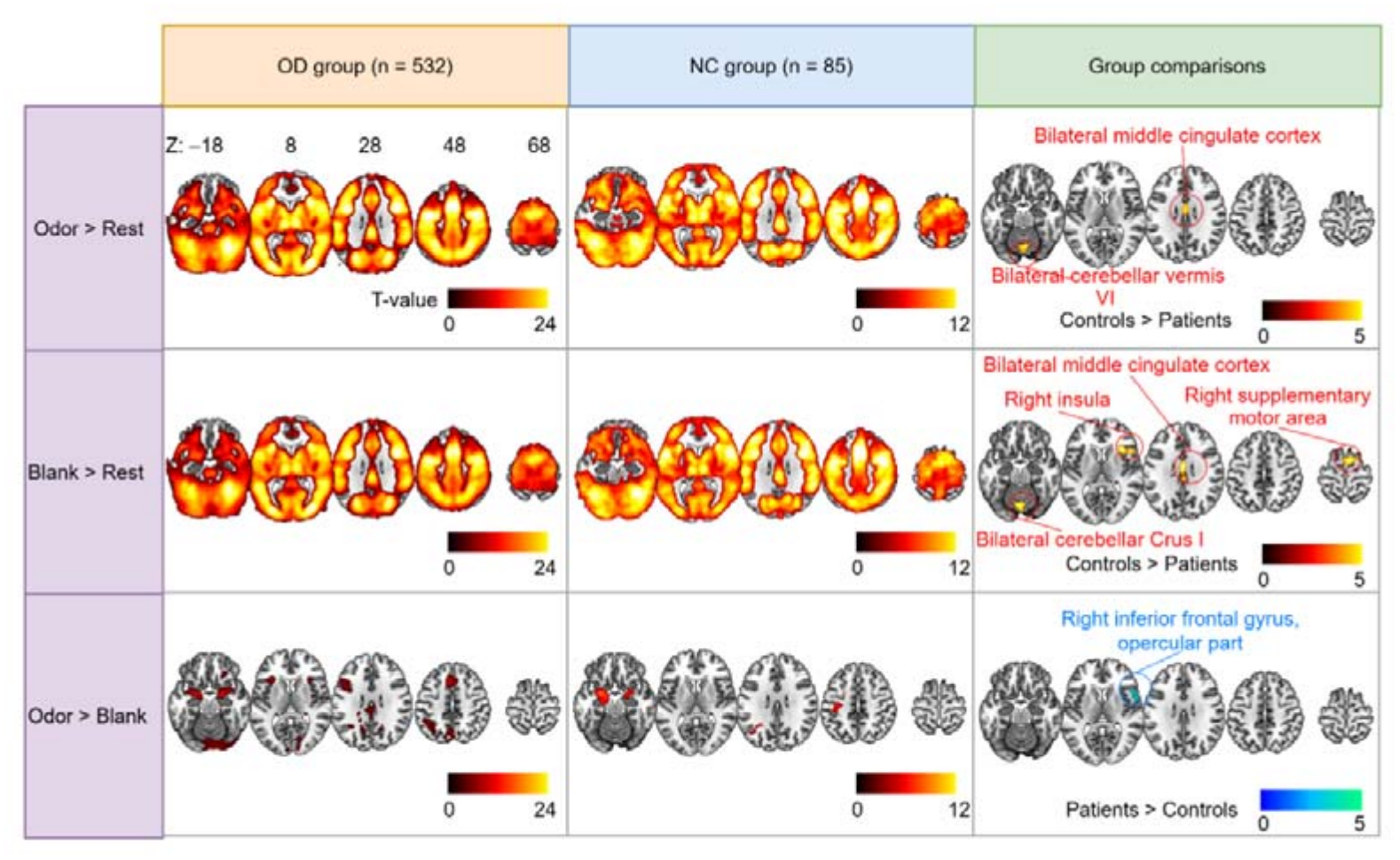
Exploratory whole-brain odor-related activation across contrasts and groups. Whole-brain statistical maps are shown for patients with olfactory dysfunction (OD) group, normosmic control (NC) group, and the corresponding between-group comparisons for the Odor > rest, Blank > rest, and Odor > blank contrasts. Within-group maps illustrate task-related activation patterns in each group, whereas between-group maps show regions with significant differences between NC and OD with sex, age and scanner/protocol as covariates. Axial sections at MNI *z* coordinates of −18, 8, 28, 48, and 68 mm are displayed in all panels. Statistical maps are thresholded at *P = 0.001* (uncorrected) combined with a cluster-level FWE-corrected threshold of *P = 0.05*. Selected significant clusters with group differences are anatomically labeled. Images are displayed in neurological convention on the MNI152 template.

**Table 2.** Whole-brain activation and group-comparison results.

| **Contrast** | **Group / comparison** | **Cluster extent, *k*** | **Region** | **Peak *Z*** | **MNI** |  |  | **Cluster-level *P*<sub>FWE</sub>** |
|  |  |  |  |  | **x** | **y** | **z** |  |
|---|---|---|---|---|---|---|---|---|
| **Within-group activation** |  |  |  |  |  |  |  |  |
| Odor > blank | NC group | 225 | Left amygdala | 6.14 | −24 | −1 | −19 | <0.001 |
|  |  | 107 | Left angular gyrus | 4.13 | −30 | −52 | 35 | 0.003 |
|  |  | 83 | Right amygdala | 5.15 | 18 | −1 | −13 | 0.011 |
|  |  | 59 | Left postcentral gyrus | 4.38 | −36 | −22 | 50 | 0.046 |
| Odor > blank | OD group | 526 | Midline/left calcarine cortex | 4.83 | −6 | −94 | 5 | < 0.001 |
|  |  | 478 | Right hippocampus | Inf | 18 | −4 | −16 | < 0.001 |
|  |  | 442 | Left/midline precuneus | 5.04 | −3 | −76 | 59 | < 0.001 |
|  |  | 435 | Left amygdala | Inf | −18 | −4 | −13 | < 0.001 |
|  |  | 278 | Left precentral gyrus | 5.89 | −39 | 5 | 38 | < 0.001 |
|  |  | 207 | Left inferior parietal lobule | 5.24 | −33 | −52 | 41 | < 0.001 |
|  |  | 206 | Left supplementary motor area | 7.29 | −6 | 20 | 47 | < 0.001 |
| **Between-group comparisons** |  |  |  |  |  |  |  |  |
| Odor > rest | NC group > OD group | 123 | Midline middle cingulate region | 5.28 | 0 | −31 | 23 | 0.013 |
|  |  | 119 | Cerebellar vermis VI | 4.06 | 3 | −70 | −16 | 0.015 |
| Blank > rest | NC group > OD group | 169 | Left cerebellar Crus I | 4.38 | −3 | −76 | −22 | 0.002 |
|  |  | 165 | Right insula | 4.58 | 36 | 20 | 8 | 0.002 |
|  |  | 162 | Midline middle cingulate region | 5.22 | 0 | −10 | 26 | 0.002 |
|  |  | 128 | Right supplementary motor area | 4.60 | 6 | 5 | 68 | 0.007 |
| Odor > blank | OD group > NC group | 87 | Pons | 4.61 | 6 | −28 | −37 | 0.010 |
|  |  | 84 | Right inferior frontal gyrus, opercular part | 3.89 | 48 | 17 | 5 | 0.012 |

Results are significant at a cluster-forming threshold of *P* = 0.001 (uncorrected) combined with a cluster-level FWE-corrected threshold of *P* = 0.05. Inf indicates that the SPM-derived *Z*-equivalent exceeded the numerical range of the transformation from the corresponding *T* statistic. NC, normosmic control; OD, olfactory dysfunction. MNI, Montreal Neurological Institute; *k*, cluster size in voxels.

In group comparisons, patient group showed reduced activation compared to normosmic group in the bilateral middle cingulate cortex and cerebellum (cerebellar Crus I) for the odor > rest contrast. For blank > rest, reduced activation was also observed in these regions, with additional reductions in the right insula and right supplementary motor area. In contrast, for the odor > blank contrast, patients exhibited greater activation than normosmic individuals in the right opercular part of the inferior frontal gyrus and the brainstem. (**Figure 6**; **Table 2**).

#### Association between brain activation, perceptual intensity and clinical characteristics

Across all participants (**Supplementary Table S2**), higher perceived odor intensity was positively associated with odor versus rest activation in the bilateral amygdala, with clusters extending into the adjacent piriform cortex, hippocampal/parahippocampal, and entorhinal regions, and additional clusters were observed in the right calcarine cortex, left supplementary motor area, and posterior cingulate region. Lower perceived odor intensity was associated with stronger odor versus rest activation in the right anterior cingulate cortex. The perceived odor-minus-blank intensity difference was not associated with odor versus blank activation. In contrast, larger perceptual differences were associated with weaker activation in the right anterior insula, extending into the adjacent inferior frontal cortex, and in the right middle frontal gyrus. Additional clusters were identified in the left cerebellar lobule VI and right fusiform gyrus. No positive associations were observed between olfactory function and odor versus rest or odor versus blank activation. For odor versus rest, worse olfactory function was associated with stronger activation in the left frontal sub-gyral white matter, with extension toward the adjacent cingulate regions. For odor versus blank, worse olfactory function was associated with stronger activation in a large right superior medial frontal region extending across the midline, as well as in the right orbital inferior frontal gyrus, bilateral inferior parietal lobule with extension into the angular and supramarginal gyri, and bilateral middle cingulate cortex. For blank versus rest, no associations were observed between olfactory function and brain activation.

Within the patient group (**Supplementary Table S3**), higher odor intensity was also associated with stronger bilateral odor versus rest activation in the right amygdala and extended into the bilateral olfactory and hippocampal/parahippocampal regions. An additional cluster was observed in the right orbitofrontal cortex. Lower perceived odor intensity was associated with stronger odor versus rest activation in the left superior medial frontal gyrus and extended bilaterally into the anterior cingulate cortex. A larger odor-minus-blank intensity difference was associated with weaker odor versus blank activation in the right insula, right middle frontal gyrus, left cerebellar lobule VI and right fusiform gyrus. No positive associations were identified between olfactory function and activation for either contrast. For odor versus rest, worse olfactory function was associated with stronger activation in the right superior frontal gyrus, extending into the superior medial frontal and adjacent cingulate regions, and in left frontal sub-gyral white matter. For odor versus blank, worser olfactory function was associated with stronger activation in the right medial frontal and precentral regions, bilateral inferior parietal cortex, bilateral precuneus, and the left middle cingulate cortex. Longer duration of olfactory dysfunction was associated with stronger activation in the bilateral anterior cingulate region and the left rolandic operculum–insula region. for odor versus rest. No significant associations were identified between duration of olfactory dysfunction and brain activation for odor versus blank. For odor versus rest, a one-way ANCOVA revealed a significant main effect of etiology in the anterior cingulate cortex after adjustment for age, sex, and scanner. Post hoc comparisons indicated greater activation in patients with congenital olfactory dysfunction than in patients with other etiologies. The activation during odor exposure compared to blank exposure did not differ significantly across etiological subgroups. For blank versus rest, no associations were observed between brain activation and perceptual intensity and clinical characteristics.

## Discussion

We characterized brain responses to odor exposure in a large clinical population and examined in how far these responses depend on olfactory dysfunction severity duration, and etiology. Both the patient and control group showed greater activation in olfactory regions in amygdala, hippocampus orbitofrontal cortex during odor exposure than during blank exposure, consistent with their higher intensity ratings for odor. Compared with the control group, the patient group showed reduced activation in the amygdala during odor exposure compared to both odorless air exposure and visual fixation, whereas reductions during odorless air exposure compared to fixation were more widespread, particularly in higher-order olfactory-associated regions. Activation in primary olfactory regions during odor exposure compared to visual fixation was positively associated with olfactory ability and perceived odor intensity. In contrast, greater perceived odor versus odorless air intensity differences were associated with lower odor versus odorless air contrast responses in higher-order olfactory-associated regions. Longer disease duration was associated with reduced odor versus odorless air responses in the amygdala and orbitofrontal cortex, whereas etiology-related differences were limited. Exploratory whole-brain analyses additionally identified greater anterior cingulate activation in patients with congenital olfactory dysfunction than in those with other etiologies.

Compared with the normosmic control group, the patient group showed reduced activation during both odor and odorless air exposure compared to visual fixation in in the left gyrus rectus and amygdala. The gyrus rectus is located on the medial orbital surface of the frontal lobe, adjacent to the orbitofrontal cortex. Previous structural MRI studies have reported reduced regional gray matter volume in orbitofrontal regions and the gyrus rectus in patients with olfactory dysfunction.^43–47^ The amygdala is a key olfactory region involved in processing odor intensity and affective significance.^48,49^ Reduced amygdala activation is consistent with previous functional neuroimaging findings.^12–15^ Consistent with previous studies, our results showed that activation of primary olfactory regions positively correlates with both perceptual characteristics of odor^50–52^ and olfactory ability.^16,53,54^ In contrast, reductions during odorless air exposure were more widespread in patients?, particularly involving the orbitofrontal cortex and insula. Previous studies have demonstrated that sniffing without odor stimulation can activate olfactory regions, including the orbitofrontal cortex,^31,55^ while olfactory attention can modulate activity and connectivity within olfactory networks.^34^ In the present paradigm, participants were instructed to sniff without knowing whether an odor would be delivered, suggesting that the reduced activation during odorless air exposure may involve processes associated with active olfactory sampling, rather than odorant processing alone. Previous studies have demonstrated that the anterior insula is involved in attention-demanding olfactory processing, including actively searching for odors and discriminating between odor stimuli.^56,57^ In the present task, stronger anterior insular recruitment in normosmic individuals during odorless air exposure may reflect continued monitoring for expected olfactory input. Together, these findings suggest that responses in primary olfactory regions are more closely linked to odor stimulation and individual differences in olfactory ability, whereas reduced responses in higher-order olfactory regions may reflect altered engagement of processes involved in active olfactory sampling, including attention and anticipation.

Given that both odor and odorless air exposure were preceded by a cue that led participants to expect odor stimulation, the odor versus blank comparison can provide a more specific assessment of the degree of brain activation related to actual odor perception. Within both groups, odors were perceived as more intense than odorless air, and this was accompanied by significant odor versus blank activation in primary and secondary olfactory regions. Patient and control group showed largely similar brain responses to odor compared to odorless air trials, with a significant group difference detected in the left amygdala and the right middle temporal pole. The amygdala finding was consistent with the reduced activation observed during odor exposure compared to fixation. The temporal pole is strongly interconnected with the amygdala, orbitofrontal cortex, piriform cortex, and insula and has been implicated in higher-order olfactory function,^58^ including odor naming^59^ and odor-evoked autobiographical memory retrieval.^53^ Structural alterations of this region have been reported in olfactory dysfunction, particularly after head trauma.^45,60,61^ In addition, across all participants, the larger perceived intensity difference between odor and odorless air trials was associated with lower odor versus odorless air responses in the bilateral insula, orbitofrontal cortex, anterior cingulate cortex, and superior temporal pole. This appears inconsistent with previous reports linking better olfactory ability or greater perceived intensity to stronger activation in olfactory regions.^15,16,29,50,52–54^ However, those associations have typically been examined for odor responses compared to rest or expected odorless air exposure. In contrast, our paradigm maintained odor expectation across both odor and blank trials, allowing us to assess neural responses to odor stimulation beyond those associated with odor expectation. Reichert *et al.*^29^ similarly found no significant association between olfactory ability and odor versus odorless air responses using a subset of the present dataset, although olfactory ability was associated with the recruitment of sensory processing networks during both odor and odorless air exposure. Our findings extend these observations to a substantially larger and more clinically heterogeneous patient population. One possible interpretation is that when odor and air are perceptually less distinct, as is the case in OD patients? processing the weak or ambiguous olfactory input may require greater recruitment of higher-order olfactory regions. Consistent with our interpretation, Katata *et al.*^62^ reported that activation in the bilateral middle orbitofrontal cortex was more often observed in participants who failed to name the odors, which was interpreted as a greater effort when identifying the odors. Exploratory whole-brain analyses within the patient group identified negative associations with olfactory ability in the right superior medial frontal and precentral gyri, bilateral angular gyri, and precuneus. Some of these regions, overlap with regions commonly associated with the default mode network, which is involved in internally directed cognitive processes and typically shows reduced activity during externally focused tasks.^63,64^ Similarly, Pellegrino, Farruggia, Small and Veldhuizen ^18^ reported greater responses to odor versus odorless air in the posterior cingulate and ventromedial prefrontal cortex in patients with more severe post-traumatic olfactory impairment, despite relatively preserved piriform cortex responses. Previous resting-state studies have reported altered interactions between the olfactory and default-mode networks in olfactory dysfunction.^65^ Collectively, these findings suggest that worse olfactory ability may be accompanied not only by altered responses within core olfactory regions, but also by altered engagement of broader association networks.

Longer duration of olfactory dysfunction was associated with reduced odor versus odorless air responses in the amygdala and orbitofrontal cortex. Previous studies have linked longer duration of olfactory dysfunction to reduced olfactory bulb volume,^66,67^ and greater atrophy in olfactory cortical regions.^68,69^ Functional neuroimaging evidence is limited but provides complementary support: in post-traumatic olfactory dysfunction, Han *et al.*^12^ reported negative associations between duration and odor-evoked responses in the right primary olfactory cortex in hyposmia patients, with corresponding associations in the insula and orbitofrontal cortex in anosmic patients. Longitudinal studies have further demonstrated changes in olfactory-related brain activation following recovery or intervention, including increased orbitofrontal responses following sinonasal surgery^70^ and changes in amygdala and orbitofrontal responses following olfactory training^71^. Together, these findings suggest that neural responses in olfactory regions may change over the course of olfactory dysfunction, especially in primary olfactory regions and orbitofrontal cortex.

No significant differences in brain activation across etiological subgroups were identified in the fROI analyses, despite the large patient sample. Although different etiologies involve distinct underlying mechanisms, the absence of robust differences suggests that alterations in olfactory brain responses may be shared across different causes of olfactory dysfunction. Together with the observed associations between brain responses and olfactory ability, these findings highlight the potential importance of current olfactory ability, rather than etiology, in explaining individual differences in brain activation. However, substantial variability in disease severity, duration, and olfactory ability within each etiological subgroup may have contributed to the absence of clear between-group differences. Furthermore, our analyses focused on several major causes of olfactory dysfunction, but neurodegenerative etiologies such as Parkinson’s disease were not examined as a separate subgroup given the small sample size of those patients in our dataset. Interestingly, exploratory whole-brain analyses revealed greater activation in the anterior cingulate cortex during odor exposure compared to fixation in patients with congenital olfactory dysfunction compared to? those with other etiologies. Previous structural MRI studies have reported differences in olfactory-related brain morphology between congenital and acquired olfactory dysfunction,^22,23^ although their functional implications remain unclear. Furthermore, altered nasal airflow patterns have been reported in individuals with isolated congenital anosmia compared with normosmic individuals,^32^ although it remains unknown whether such differences also exist between congenital and acquired olfactory dysfunction. Overall, although fROI analyses showed no significant differences among etiological groups, exploratory whole-brain analysis identified greater anterior cingulate responses in congenital olfactory dysfunction, which warrants further investigation.

Several limitations should be acknowledged. First, the use of two MRI scanners with different acquisition protocols introduces variability; this was addressed statistically, but residual effects cannot be fully excluded. Second, the cross-sectional design limits our ability to determine how neural responses change over the course of olfactory dysfunction, particularly in relation to disease duration and recovery. Third, the absence of direct monitoring of sniffing or respiratory behavior prevented us from determining their potential contribution to the observed brain responses.

In conclusion, our findings indicate that olfactory dysfunction is associated with reduced neural responses during both odor and odorless air exposure. Reduced activation in higher-order olfactory regions may reflect altered engagement of processes involved in active olfactory sampling, including attention and anticipation, whereas responses in primary olfactory regions appear more closely linked to odor stimulation and individual differences in perceptual intensity and clinical characteristics, including olfactory ability, and disease duration. Etiology-related differences were generally limited. To our knowledge, this is the largest task-based fMRI study of olfactory dysfunction to date, providing a comprehensive characterization of task-related neural responses in a clinically heterogeneous population and establishing a reference for future neuroimaging research on olfactory dysfunction. The findings highlights the importance of including an active odorless air control when investigating olfactory dysfunction using fMRI, as comparisons against fixation alone may also capture differences in task-related processing beyond odor stimulation. Future longitudinal studies integrating structural and functional imaging may help clarify how alterations in regional brain activation relate to broader network changes and clinical trajectories, potentially can complement clinical olfactory assessments, predict recovery, or monitor responses to treatment.

## Data availability

Group-level statistical maps are publicly available through NeuroVault [https://neurovault.org/collections/WJVVTIQH/]. Individual-level clinical and MRI data are not publicly available due to participant privacy and data-protection requirements. Requests for access can be directed to the corresponding author and will be evaluated in accordance with participant consent and institutional data-sharing policies.

## Acknowledgements

We sincerely thank all the MRI technicians from the Radiology department, and the clinical assistants in the Otorhinolaryngology department at Hospital Gelderse Vallei, Ede, The Netherlands, for their contributions to MRI data acquisition and clinical assessment. The use of the 3T MRI facility has been made possible by Wageningen University Shared Research Facilities.

## Supplementary material

Supplementary material is online at medRxiv.

## AI statement

During the conduct of this study and preparation of the manuscript, ChatGPT (OpenAI; GPT-5.6 and GPT-6.2) was used to assist in developing, refining, and debugging MATLAB and Python scripts for data processing and analysis, and in generating an illustrative thumbnail. The authors directed these tasks, reviewed and validated the generated code, and reviewed and refined the thumbnail. The authors take full responsibility for the scientific accuracy and integrity of the work.

