## Supplementary material for "Olfactory task-related brain responses in 532 patients with olfactory dysfunction"

**Supplementary Table S1 Characteristics of patients with olfactory dysfunction by etiology subgroup**

| Characteristic | Posttraumatic | Sinonasal | Postinfectious | Congenital | Idiopathic | Others* |
|---|---|---|---|---|---|---|
| *n* | 83 | 110 | 162 | 34 | 115 | 28 |
| Age, years, mean (SD) | 51.3 (16.1) | 57.7 (14.6) | 58.4 (12.8) | 31.3 (13.8) | 61.4 (13.7) | 61.8 (14.4) |
| Sex, female /male, *n* (%) | 53 (63.9%) / 30 (36.1%) | 49 (44.5%) / 61 (55.5%) | 100 (61.7%) / 62 (38.3%) | 19 (55.9%) / 15 (44.1%) | 64 (55.7%) / 51 (44.3%) | 16 (57.1%) / 12 (42.9%) |
| Converted 16-item identification score (smell), mean (SD) | 5.2 (2.3) | 5.7 (2.9) | 7.3 (2.9) | 4.2 (1.3) | 5.8 (2.7) | 7.9 (3.8) |
| Disease duration, years, median [IQR]; counted *n*/*N* (%) | 2.5 [1.5, 5.6]; 78/83 (94.0%) counted | 8.0 [3.0, 11.8]; 97/110 (88.2%) counted | 2.0 [1.5, 3.8]; 154/162 (95.1%) counted | 29.4 [19.5, 38.4]; 34/34 (100.0%) counted | 5.0 [2.5, 8.5]; 99/115 (86.1%) counted | 3.2 [1.2, 8.7]; 20/28 (71.4%) counted |
| Scanner, Siemens /Philips, *n* (%) | 69 (83.1%) / 14 (16.9%) | 93 (84.5%) / 17 (15.5%) | 127 (78.4%) / 35 (21.6%) | 31 (91.2%) / 3 (8.8%) | 105 (91.3%) / 10 (8.7%) | 18 (64.3%) / 10 (35.7%) |
| intensity, mean (SD) | 34.7 (21.6) | 38.8 (21.0) | 43.7 (21.9) | 46.3 (9.0) | 40.9 (20.6) | 53.2 (22.4) |
| Blank_intensity, mean (SD) | 8.4 (12.9) | 8.7 (14.0) | 13.1 (14.9) | 5.8 (12.8) | 12.8 (16.9) | 16.0 (15.1) |

* Other etiologies included Alzheimer’s disease, Parkinson’s disease, multiple sclerosis, postsurgical olfactory dysfunction. Because of the small numbers in these categories, they were excluded from the etiology analyses.

*n*, sample size; SD, standard deviation; IQR, interquartile range; n/N (%), count and percentage.

**Supplementary Table S2 Associations between brain activation, perceptual intensity and olfactory function across the full sample ($n$ = 617)**

| Direction | Contrast | Correlation | Region | Cluster extent, $k$ | Peak $Z$ | MNI | | | Cluster-level $P_{FWE}$ |
|---|---|---|---|---|---|---|---|---|---|
| | | | | | | **x** | **y** | **z** | |
| Positive | Odor > rest | Odor intensity | Left amygdala | 321 | 5.66 | −18 | 2 | −16 | < 0.001 |
| | | | Left supplementary motor area | 133 | 5.06 | −6 | 14 | 50 | 0.013 |
| | | | Right calcarine cortex | 117 | 4.18 | 15 | −76 | 8 | 0.021 |
| | | | Left posterior cingulate cortex | 111 | 4.00 | −6 | −37 | 5 | 0.026 |
| Negative | Odor > rest | Odor intensity | Right anterior cingulate | 92 | 4.34 | 18 | 41 | 8 | 0.049 |
| Negative | Odor > rest | Olfactory function | Left frontal sub-gyral white matter | 266 | 5.14 | −21 | 8 | 35 | < 0.001 |
| Negative | Odor > blank | Intensity difference | Right insula | 1,139 | 5.58 | 42 | 26 | −1 | < 0.001 |
| | | | Left cerebellar lobule VI | 390 | 5.28 | −27 | −67 | −19 | < 0.001 |
| | | | Right fusiform gyrus | 343 | 4.93 | 39 | −61 | −19 | < 0.001 |
| | | | Left rolandic operculum | 309 | 4.48 | −48 | 5 | 2 | < 0.001 |
| | | | Right thalamic | 117 | 4.56 | 24 | −13 | 5 | 0.004 |
| | | | Right precentral gyrus | 104 | 4.58 | 42 | −7 | 56 | 0.007 |
| | | | Left middle frontal gyrus | 100 | 4.31 | −30 | 41 | 32 | 0.008 |
| | | | Right middle orbital frontal gyrus | 70 | 3.85 | 42 | 47 | −1 | 0.037 |
| | | | Right supplementary motor area | 69 | 4.11 | 9 | 5 | 71 | 0.039 |
| Negative | Odor > blank | Olfactory function | Right superior medial frontal gyrus | 1,312 | 5.44 | 6 | 41 | 32 | < 0.001 |
| | | | Right inferior parietal lobule | 156 | 4.86 | 54 | −49 | 38 | 0.001 |
| | | | Right inferior frontal gyrus, orbital part | 135 | 4.39 | 45 | 26 | −4 | 0.001 |
| | | | Left middle cingulate cortex | 123 | 3.94 | −9 | 2 | 35 | 0.002 |
| | | | Right middle cingulate cortex | 119 | 4.77 | 12 | −13 | 38 | 0.003 |
| | | | Left supramarginal gyrus | 98 | 4.30 | −57 | −52 | 29 | 0.008 |

Abbreviations: MNI, Montreal Neurological Institute; $k$, cluster size in voxels.

Results are significant at a cluster-forming threshold of $P = 0.001$ (uncorrected) combined with a cluster-level FWE-corrected threshold of $P = 0.05$.

**Supplementary Table S3 Associations between brain activation, perceptual intensity and clinical characteristics in patients with olfactory dysfunction ($n$=532)**

| Effect | Contrast | Predictor | Region | Cluster extent, $k$ | Peak $Z$ | MNI | | | Cluster-level $P_{FWE}$ |
| --- | --- | --- | --- | --- | --- | --- | --- | --- | --- |
| | | | | | | **x** | **y** | **z** | |
| Positive | Odor > rest | Odor intensity | Left amygdala | 370 | 5.39 | 21 | −4 | −13 | <0.001 |
| | | | Right orbital inferior frontal gyrus | 85 | 4.22 | 36 | 38 | −19 | 0.034 |
| Negative | Odor > rest | Odor intensity | Left superior medial frontal gyrus | 176 | 4.05 | −12 | 50 | 14 | 0.001 |
| Negative | Odor > rest | Olfactory function | Right superior frontal gyrus | 131 | 4.50 | 15 | 23 | 44 | 0.005 |
| | | | Left frontal sub-gyral white matter | 110 | 4.94 | −21 | 8 | 35 | 0.012 |
| *F*-test | Odor > rest | Etiology | Left anterior cingulate region | 173 | 5.37 | −6 | 53 | 8 | 0.001 |
| Negative | Odor>blank | Intensity difference | Right insula | 99 | 4.57 | 42 | 23 | 2 | 0.005 |
| | | | Right middle frontal gyrus | 85 | 4.06 | 39 | 32 | 35 | 0.011 |
| | | | Left cerebellar lobule VI | 75 | 4.42 | −27 | −67 | −19 | 0.020 |
| | | | Right fusiform gyrus | 72 | 4.35 | 36 | −58 | −19 | 0.023 |
| Negative | Odor > blank | Olfactory function | Right superior medial frontal gyrus | 502 | 4.69 | 6 | 38 | 41 | <0.001 |
| | | | Right precentral gyrus | 125 | 4.39 | 36 | −1 | 38 | <0.001 |
| | | | Left angular gyrus | 121 | 4.17 | −45 | −52 | 29 | 0.002 |
| | | | Right angular gyrus | 95 | 3.91 | 57 | −52 | 32 | 0.007 |
| | | | Left precuneus | 92 | 4.19 | −12 | −52 | 38 | 0.008 |
| | | | Right precuneus | 65 | 3.84 | 9 | −46 | 56 | 0.035 |
| Positive | Odor > blank | Duration | Right anterior cingulate cortex | 264 | 4.47 | 12 | 50 | 11 | <0.001 |
| | | | Left insula | 75 | 4.28 | −48 | 2 | 5 | 0.017 |

Abbreviations: MNI, Montreal Neurological Institute; $k$, cluster size in voxels.

Results are significant at a cluster-forming threshold of $P = 0.001$ (uncorrected) combined with a cluster-level FWE-corrected threshold of $P = 0.05$.

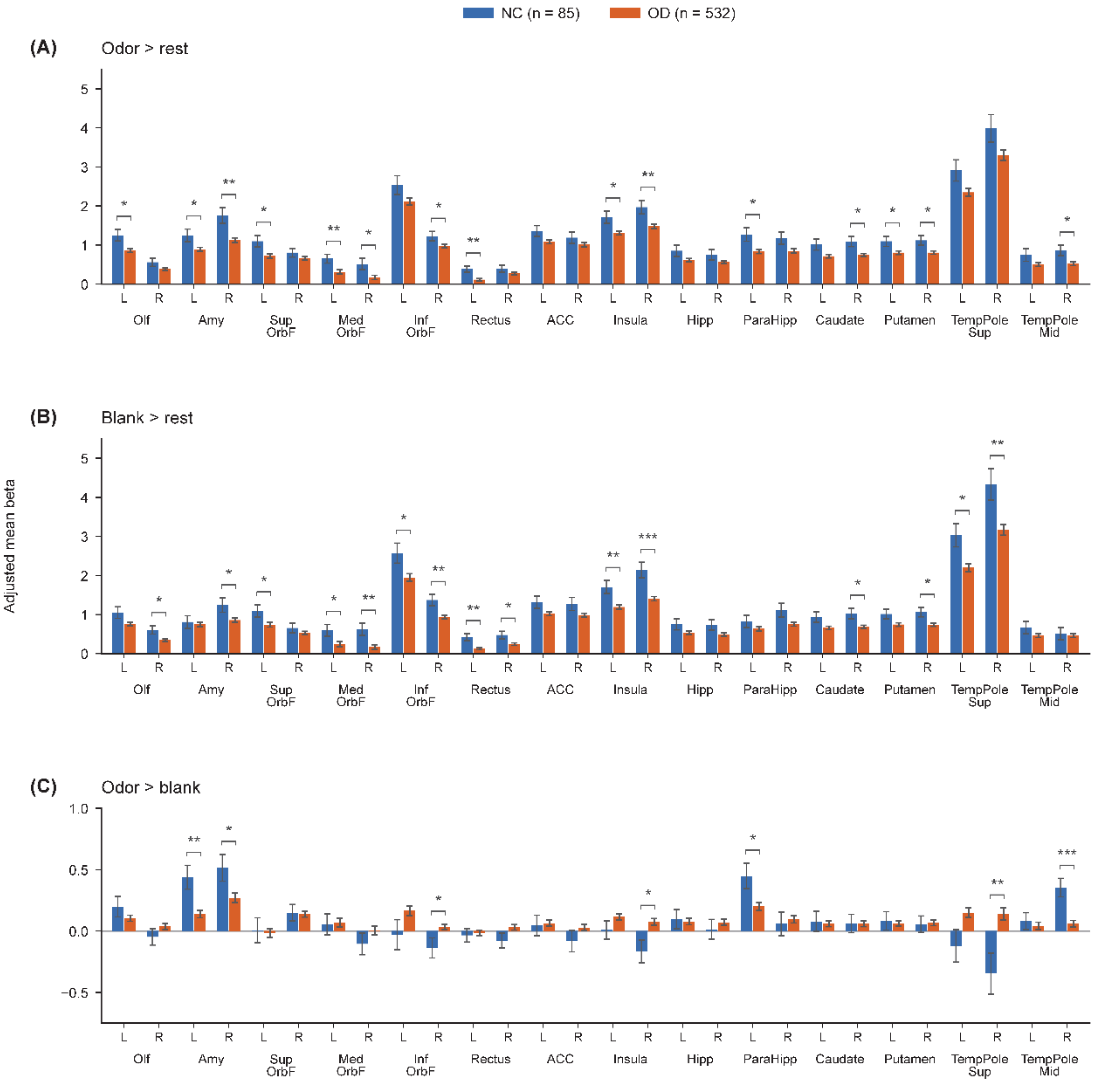


**Supplementary Figure S1 ROI-based group differences in task-related responses.** Estimated marginal mean contrast values are shown for olfactory dysfunction (OD, orange) group, normosmic control (NC, blue) across 28 predefined olfactory fROIs for **(A)** odor > rest, **(B)** blank > rest, and (**C)** odor > blank. Error bars indicate standard errors of the adjusted marginal means. Group comparisons were adjusted for age, sex, and scanner/protocol. Asterisks indicate statistical significance after FDR correction across the 28 ROIs within each contrast: *$q < 0.05$, **$q < 0.01$, and ***$q < 0.001$. Abbreviations: Olf, olfactory cortex; Amy, amygdala; Sup OrbF, superior orbitofrontal cortex; Med OrbF, medial orbitofrontal cortex; Inf OrbF, inferior orbitofrontal cortex; Rectus, gyrus rectus; ACC, anterior cingulate cortex; Insula, insula; Hipp, hippocampus; ParaHipp, parahippocampal gyrus; TempPole Sup, superior temporal pole; TempPole Mid, middle temporal pole; L, left; R, right; NC, normosmic control group; OD, olfactory dysfunction group.

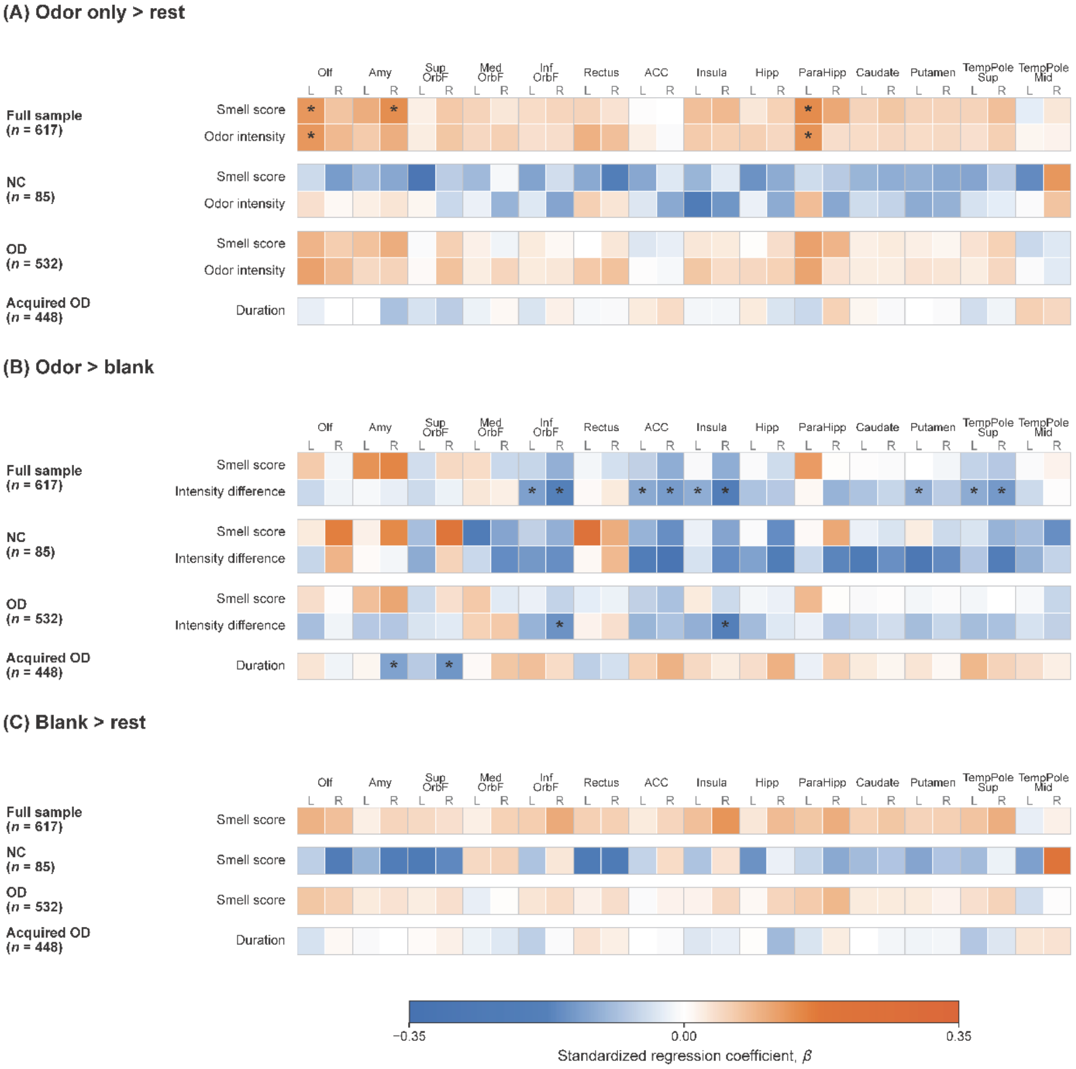



**Supplementary Figure S2 Associations between fROI activation and perceived odor intensity and clinical characteristics.** Heatmaps show standardized regression coefficients ($\beta$) across the 28 olfactory fROIs for the full sample and patients with olfactory dysfunction (OD). Positive and negative coefficients indicate associations in the corresponding direction. Asterisks denote associations surviving FDR correction across the 28 fROIs within each contrast–predictor family ($q < 0.05$). Models were adjusted for age, sex, and scanner/protocol. Duration analyses were restricted to patients with acquired olfactory dysfunction and clear duration. Abbreviations: Olf, olfactory cortex; Amy, amygdala; Sup OrbF, superior orbitofrontal cortex; Med OrbF, medial orbitofrontal cortex; Inf OrbF, inferior orbitofrontal cortex; Rectus, gyrus rectus; ACC, anterior cingulate cortex; Insula, insula; Hipp, hippocampus; ParaHipp, parahippocampal gyrus; TempPole Sup, superior temporal pole; TempPole Mid, middle temporal pole; L, left; R, right; NC, normosmic control group; OD, olfactory dysfunction group.
